# Integrating analysis of both rest-activity rhythms and sleep enriches associations between actigraphy and psychiatric symptoms in idiopathic autism and 22q11.2 deletion syndrome

**DOI:** 10.64898/2026.12.09.26369974

**Authors:** Abiola Saka, Zahraa Abdallah, Jessica Hall, Josephine Haddon, Hayley Moulding, Marianne B.M. van den Bree, Matt W. Jones

## Abstract

Sleep disturbances and alterations in 24h rest-activity rhythms (RARs) are common across neurodevelopmental conditions. However, it remains unclear whether RAR measures provide information about psychiatric outcomes beyond that captured by sleep measures. We examined sleep and RAR measures in two neurodevelopmental risk cohorts with differing aetiological bases: children and young people (CYP) with autism from the Simons Sleep Project (SSP), and CYP with 22q11.2 deletion syndrome (22q11.2DS), each with their siblings. Sleep and RAR measures were derived from wrist-worn actigraphy. Hierarchical regression models were used to evaluate whether RAR measures explained additional variation beyond sleep measures. Sleep and RAR measures were partly correlated, and grouping participants by sleep measures or by RAR measures identified different subgroups, indicating that the two domains capture partly distinct information. In SSP, one of six models survived false discovery rate correction: lower mean activity during the most active 10-hour period (M10) was associated with greater social withdrawal after adjustment for total sleep time and age (Δ*AdjR*^2^ = 0.093). In 22q11.2DS, higher M10 was associated with higher autism-related trait scores beyond age and sleep maintenance efficiency (Δ*AdjR*^2^ = 0.152). The direction of association and the behavioural outcomes differed between cohorts, and the corresponding model for autism-related traits in SSP showed no association. These findings suggest that daytime activity amplitude may carry behavioural information not captured by sleep measures, although the nature of this information appears to depend on the population and outcome studied. Replication in larger, longitudinal cohorts is needed.

## 1 Introduction

Wearable actigraphy devices afford powerful opportunities to quantify and track the sleep problems commonly associated with neurodevelopmental, behavioural and psychiatric heterogeneity (Smith et al., 2018; Zhang et al., 2025b). Actigraphy-derived sleep measures, including total sleep time (TST), wake after sleep onset (WASO) and sleep efficiency, describe the duration and continuity of the nocturnal sleep period. However, sleep is only one feature of the 24-hour cycle. Rest-activity rhythms (RARs) describe how activity is distributed across the day and night, including day-to-day regularity, within-day fragmentation, amplitude, and the timing of active and inactive periods (Witting et al., 1990; Van Someren, 1999).

Actigraphy captures both sleep and RAR domains because it permits continuous monitoring in the home environment over multiple days or weeks (Ancoli-Israel et al., 2015; Zhang et al., 2025a; Ho et al., 2024). Consequently, behavioural and psychiatric characteristics may be associated with aspects of daily rhythmic organisation that are not fully reflected by sleep measures alone. Evidence from adolescent and adult populations suggests that sleep and RAR measures are only partially related: even when both are derived from the same actigraphy recordings, associations between sleep duration, sleep continuity and RAR metrics such as interdaily stability (IS) and mean activity during the most active 10-hour period (M10) are generally modest (Borisenkov et al., 2022; Walsh et al., 2025). However, relatively few studies have directly tested whether RAR measures explain additional behavioural or psychiatric variation after accounting for sleep measures.

Whether RAR measures provide information beyond sleep measures is particularly relevant in autism. Actigraphy studies have increasingly been used to characterise sleep in children and young people (CYP) with autism, but most have focused on nocturnal measures such as sleep duration, sleep onset latency, and WASO (Fadini et al., 2015; Yavuz-Kodat et al., 2020a). Objective sleep and circadian-related measures have also been associated with behavioural characteristics in CYP with autism (Yavuz-Kodat et al., 2020b; Elkhatib Smidt et al., 2022; Bangerter et al., 2020). For example, Yavuz-Kodat et al. (2020a) examined sleep and circadian measures jointly in children with autism and reported associations with social withdrawal, irritability and stereotypic behaviours. However, these studies did not directly test whether RAR measures account for additional behavioural variation after sleep measures have been taken into account.

It also remains unclear whether relationships between sleep, RAR, and behavioural characteristics observed in idiopathic autism are also evident in other neurodevelopmental-risk populations. 22q11.2 deletion syndrome (22q11.2DS) is a rare genetic condition caused by the deletion of *≈* 50 genes on one copy of chromosome 22, and is associated with elevated rates of autism and other psychiatric symptoms (Chawner et al., 2021; Niarchou et al., 2014). Sleep difficulties are a consistent feature of 22q11.2DS, including problems with sleep initiation, fragmented sleep, and altered sleep timing (Moulding et al., 2020; Donnelly et al., 2022; O’Hora et al., 2023). However, RAR measures have received considerably less attention in this population, and the relationship between sleep, RAR, and behavioural or psychiatric outcomes has not been examined in detail. Examining 22q11.2DS alongside autism cohorts provides an opportunity to investigate whether sleep-RAR relationships are evident across neurodevelopmental-risk populations with different aetiological bases. Studies of autism typically involve individuals with diverse underlying causes, whereas neurodevelopmental and psychiatric difficulties in 22q11.2DS occur in the context of a shared pathogenic genetic variant. Consistent findings across these cohorts would therefore suggest that observed sleep-RAR relationships are not restricted to a single diagnostic population or aetiological pathway.

The present study drew on two cohorts of CYP at elevated neurodevelopmental risk, each of which included sibling controls. The Simons Sleep Project (SSP) comprised CYP with autism and their siblings (Hacohen et al., 2025). The Cardiff rare genEtic Variant ResearCH PrOgramme (ECHO) cohort comprised CYP with 22q11.2DS and their siblings (Chawner et al., 2019). This study examined whether wrist-worn wearable-derived RAR measures provide information about behavioural and psychiatric variation beyond that captured by sleep measures. Within each cohort, we addressed three aims:

1. To compare sleep and RAR measures between affected participants and their siblings.
2. To determine the extent to which sleep and RAR measures capture overlapping information, by examining their intercorrelations and whether they cluster participants in the same way.
3. To test, among affected participants, whether RAR measures explain variation in behavioural and psychiatric outcomes beyond age and sleep measures.

We hypothesised that sleep and RAR measures would be only partly related, and that RAR measures would therefore explain variation in behavioural and psychiatric outcomes beyond that explained by sleep measures.

## 2 Methods

### 2.1 Participants and Study Design

The study included two cohorts of children and young people (CYP) at elevated risk of atypical neurodevelopment. The first was the Simons Sleep Project (SSP), which included CYP with autism and their siblings without an autism diagnosis, aged 10–17 years (Hacohen et al., 2025). All SSP families were recruited from the Simons Foundation Powering Autism Research for Knowledge (SPARK) cohort, a US registry of individuals with autism and their families. Families were invited if they had two full siblings aged 10–17 years, one with a parent-reported medical diagnosis of autism and one without. All CYP with autism had previously scored above the autism cut-off (*>*15) on the caregiver-completed Social Communication Questionnaire, Lifetime Edition, as part of SPARK enrolment (these scores were not available for the present analyses), and whole-exome sequencing identified no returnable autism-related genetic findings, so autism in this cohort is considered idiopathic (Hacohen et al., 2025). A total of 102 families from 22 US states completed the study. Participants completed home-based monitoring for up to 21 nights using an EmbracePlus wrist-worn device, a Dreem 2 portable EEG system (seven EEG channels, not analyzed here), and digital sleep diaries. Siblings were not excluded on the basis of other neurodevelopmental or psychiatric conditions; in the full SSP cohort, parents reported an ADHD diagnosis for 58% of CYP with autism and 30% of siblings (Hacohen et al., 2025). They were consequently treated as a familial comparison group rather than a typically developing control group.

The second cohort, Cardiff rare genEtic Variant ResearCH PrOgramme (ECHO), comprised CYP with confirmed 22q11.2DS and their siblings without the deletion, aged 7–19 years (Moulding et al., 2020). CYP with 22q11.2DS were recruited through NHS Medical Genetics clinics in the UK, UK 22q11.2DS charities (Max Appeal!, 22qCrew and Unique), social media advertisements and family networks (Niarchou et al., 2014). Where available, a sibling, typically the one closest in age to the CYP with the deletion, was also invited. The presence of the deletion in CYP with 22q11.2DS, and its absence in siblings, was confirmed by a medical genetics laboratory report and/or microarray analysis at the MRC Centre for Neuropsychiatric Genetics and Genomics, Cardiff University. Families were invited to a sleep study comprising actigraphy, sleep diaries and at-home polysomnography, and could consent to individual components, so sample sizes differed between measures (Moulding et al., 2020). Participants completed home-based monitoring for approximately 14 days using an Actiwatch Spectrum device and sleep diaries. Polysomnography data were not included in the present analyses. Fifteen of the 40 CYP (37.5%) with 22q11.2DS who completed the Social Communication Questionnaire (SCQ) scored at or above 15, the recommended screening threshold for indicative autism spectrum disorder (ASD) (Berument et al., 1999). The SCQ is a screening measure, and these scores do not represent a diagnosis of autism. The two cohorts represent different neurodevelopmental-risk populations: SSP included CYP with autism of diverse underlying causes, while 22q11.2DS is a genetically defined condition associated with a range of neurodevelopmental and psychiatric difficulties.

The SSP cohort was recruited in the United States and the ECHO cohort in the United Kingdom. Recruitment procedures, wearable devices, monitoring protocols and behavioural measures also differed between the studies. These differences were considered when interpreting findings across cohorts.

The analytic sample comprised 138 SSP participants (74 CYP with autism and 64 siblings) and 72 participants from the ECHO cohort (46 CYP with 22q11.2DS and 26 siblings). The participants included in each analysis are specified in the Statistical Analysis section. Figure 1 summarises the study workflow.

**Figure 1:**
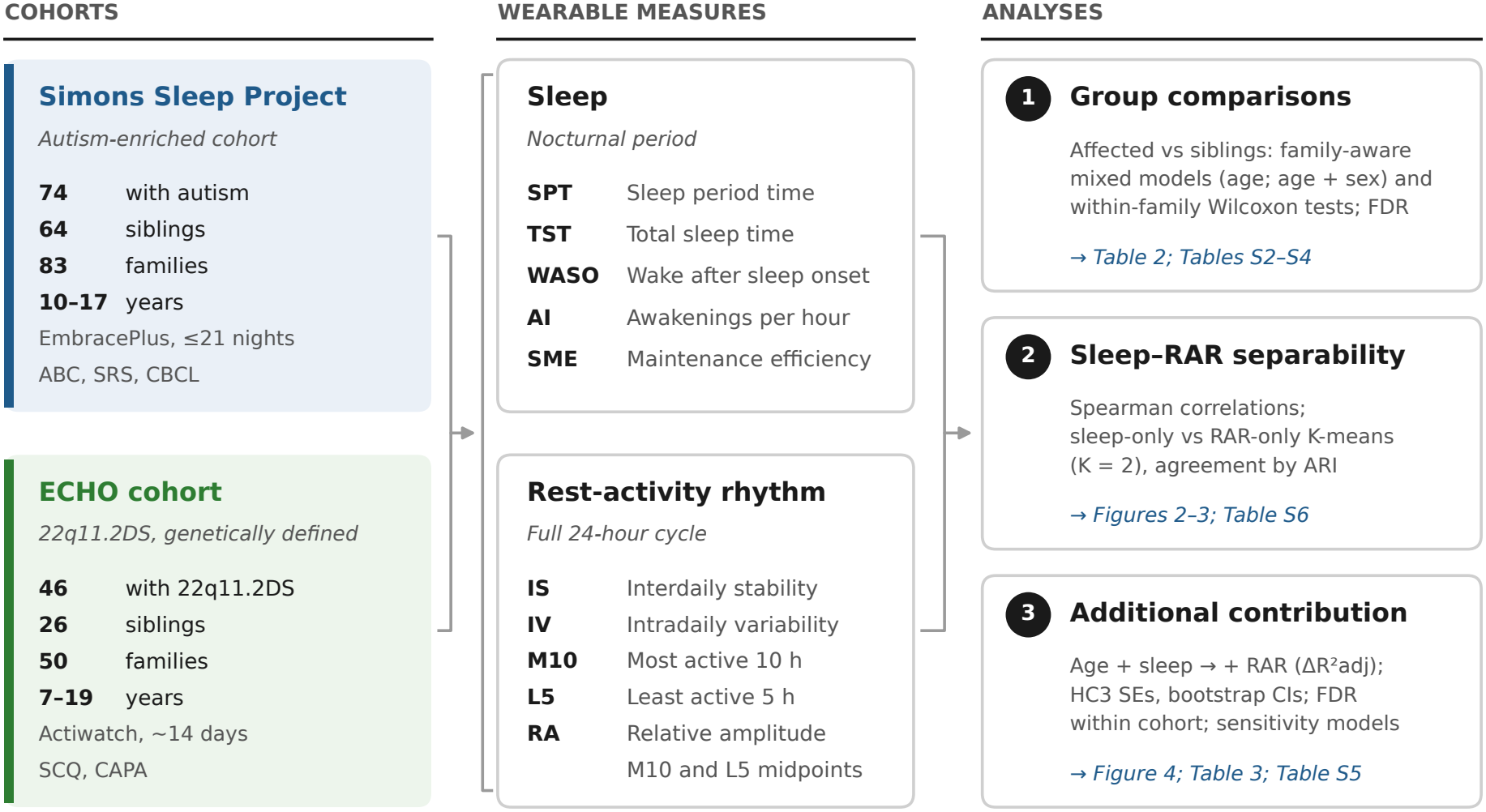
Overview of the study design, wearable-derived sleep and RAR measures, cohort-specific analyses and hierarchical regression

### 2.2 Wearable Data Processing and Quality Control

For SSP, EmbracePlus recordings were processed in 1-minute epochs using the device’s sleep-state classification. Actiwatch Spectrum recordings from the ECHO cohort were initially processed in 30-second epochs using the Oakley algorithm implemented in Sleepwatch/Actiware software (Oakley, 1997), before being resampled to 1-minute epochs.

A valid sleep day in either cohort required a sleep period time (SPT) of at least 240 minutes, total sleep time (TST) greater than 180 minutes, and no more than 180 minutes of missing data within the sleep window. Participants needed at least five valid days to be included in the sleep and RAR analyses. These criteria were used to exclude implausible recordings and days with substantial missing data. For RAR analyses, participants with more than 300 minutes of missing activity data across the cohort’s entire data collection window were also excluded. Missing hourly activity values were imputed using each participant’s mean activity for the same hour on other valid days, consistent with standard accelerometry processing (van Hees et al., 2013). We then calculated sleep and RAR measures at the participant level across valid days.

Because absolute activity amplitude differs across actigraphy platforms, activity-amplitude measures were not compared directly between cohorts. RAR measures were interpreted as indicators of behavioural rest-activity organisation. They are not direct measures of endogenous circadian phase.

### 2.3 Sleep and RAR Measures

Five sleep measures were examined: SPT, WASO, TST, awakening index (AI), and sleep maintenance efficiency (SME). TST was calculated as SPT minus WASO. AI was calculated as the number of awakenings per hour of sleep, and SME was calculated as:

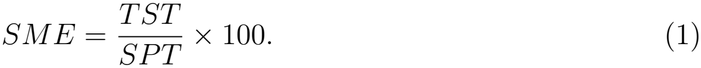

Throughout, “sleep measures” refers to these five actigraphy-derived measures of the nocturnal sleep period.

RAR characteristics were quantified using nonparametric circadian rhythm analysis (NPCRA), including interdaily stability (IS), intradaily variability (IV), mean activity during the most active 10-h period (M10), mean activity during the least active 5-h period (L5), M10 midpoint, L5 midpoint, and relative amplitude (RA) (Zhang et al., 2025a).

### 2.4 Behavioural, Psychiatric, and Medication Measures

In SSP, behavioural characteristics were assessed using caregiver-reported questionnaires: the Aberrant Behavior Checklist (ABC), Child Behavior Checklist (CBCL), Social Responsiveness Scale (SRS)(Aman et al., 1985; Achenbach and Rescorla, 2001; Constantino and Gruber, 2012). The ABC covers behavioural difficulties including irritability, hyperactivity, stereotypic behaviour, social withdrawal and inappropriate speech. The CBCL assesses emotional and behavioural difficulties, including internalising and externalising problems. The SRS measures autism-related social and communication features.

In the ECHO cohort, psychiatric symptoms were assessed with the Child and Adolescent Psychiatric Assessment (CAPA) (Angold et al., 1995), a semi-structured interview administered by the research team to the participant’s parent during a study visit. The CAPA yields symptom counts for domains including anxiety, mood, ADHD and oppositional-defiant symptoms; in the present analyses, the ADHD symptom count was used as a covariate in sensitivity analyses. Autism-related traits were assessed with the parent-completed SCQ (Berument et al., 1999). SCQ scores were analysed as a continuous measure; scores of 15 or above were classed as indicative ASD. SCQ and CAPA data were taken from the ECHO assessment closest in time to each participant’s actigraphy recording, whether before or after it (median 4.5 months for CYP with 22q11.2DS, range 10 months after to 27 months before; median 5.9 months for siblings). Full-scale IQ (FSIQ), from the four-subtest Wechsler Abbreviated Scale of Intelligence administered at the same assessment, was used as a covariate in a sensitivity analysis.

In SSP, hierarchical regression analyses examined six caregiver-reported outcomes: the ABC Social Withdrawal, Stereotypic Behaviour, Irritability and Hyperactivity/Non-Compliance subscales, the SRS total score and the CBCL total problems score. In the ECHO cohort, the analyses examined SCQ total scores. Autism-related traits were therefore measured in both cohorts, by the SRS in SSP and the SCQ in the ECHO cohort, which allowed sleep-RAR relationships with a comparable outcome to be examined in two populations with different aetiologies.

We classified medication status as no medication, sleep-affecting medication, non-sleep-affecting medication, borderline medication (agents with uncertain effects on sleep), or no medication record. In SSP, sleep-affecting medications included stimulants, selective serotonin reuptake inhibitors, alpha-2 agonists, antipsychotics, melatonin and sedating antidepressants. In the ECHO cohort, this category included melatonin, sedating agents and opioid analgesics. For sensitivity analyses, the medication-free subsample comprised participants taking no medication or only non-sleep-affecting medication. Participants taking sleep-affecting or borderline medication were excluded from this subsample. Those with no medication record were retained in the primary analyses but excluded from medication-stratified sensitivity analyses.

### 2.5 Statistical Analysis

We conducted analyses separately within each cohort unless otherwise specified. All tests were two-sided. False discovery rate (FDR) correction was applied separately to each family of primary hypotheses: sleep and RAR group-comparison measures within each cohort, and hierarchical-regression models within each cohort. The analyses specified for Aims 1–3 were the primary analyses; all other models were sensitivity or exploratory analyses.

#### 2.5.1 Aim 1: Group Comparisons

Affected participants and siblings were drawn from the same families. Unadjusted descriptive comparisons between affected participants and siblings were performed using Mann–Whitney *U* tests, with rank-biserial correlations reported as effect sizes (Table 2). Inference about group differences was based on linear mixed models, with participant group (affected participant versus sibling) and age as fixed effects and family as a random intercept. Measures were converted to z-scores within each cohort before modelling; group coefficients (*β*) therefore represent differences in standard-deviation units. Within-family differences were also examined by pairing each affected participant with their own sibling, using Wilcoxon signed-rank tests with matched-pairs rank-biserial correlations reported as effect sizes. One family contributed two siblings; siblings’ values were averaged before pairing.

In SSP, we repeated the mixed-model comparisons with sex as an additional covariate, because sex distribution differed between affected participants and siblings. Parent-reported ADHD was also common in both groups; we therefore examined whether it influenced the comparisons by adding ADHD diagnosis as a covariate, excluding siblings with ADHD, and restricting both groups to participants without ADHD.

To examine whether sleep and RAR differences were related to autism-related traits rather than to the deletion itself, we compared CYP with 22q11.2DS with and without indicative ASD (SCQ *≥* 15), all of whom share the same main genetic risk factor. This contrast parallels the autism–sibling comparison in SSP and complements the dimensional SCQ analysis in Aim 3 by examining the full set of sleep and RAR measures in participants above a clinically used screening threshold. This analysis was not specified in advance and is reported as exploratory. Groups were compared using Mann–Whitney *U* tests with rank-biserial correlations, with FDR correction across the 12 measures.

#### 2.5.2 Aim 2: Sleep-RAR Separability

Sleep-RAR separability analyses were conducted in affected participants only (CYP with autism in SSP and CYP with 22q11.2DS in the ECHO cohort). Corresponding analyses in sibling groups were conducted as a sensitivity analysis and are reported in Supplementary Figures S1 and S2 and Supplementary Table S6. We used Spearman correlations to examine relationships between sleep and RAR measures. K-means clustering was used to examine whether sleep and RAR measures identified similar participant-level groupings. Sleep and RAR features were clustered separately, after z-score standardisation. The sleep feature set comprised SPT, TST, WASO, AI and SME. The RAR feature set comprised IS, IV, M10, L5, M10 midpoint and L5 midpoint. M10 and L5 quantify activity amplitude during the most and least active periods of the day, respectively; their midpoints indicate the timing of these periods. The number of clusters was fixed at two for both domains in advance, rather than selected from the data, so that the two solutions were directly comparable and agreement was not inflated by tuning them to the data. Agreement between the two sets of participant classifications was assessed using the adjusted Rand index (ARI), where values close to zero indicate little agreement.

#### 2.5.3 Aim 3: Additional Contribution of RAR Measures to Psychiatry Outcomes

Hierarchical regression models examined whether individual RAR measures explained behavioural variation beyond sleep measures. These analyses included affected participants only: 74 CYP with autism in SSP and the 37 CYP with 22q11.2DS with complete SCQ and age data. Siblings were not included in the primary models because their behavioural scores were concentrated at the low end of each scale, leaving little variation to explain, and because only 18 siblings in the 22q11.2DS cohort had SCQ data; the corresponding models in SSP siblings are reported in Supplementary Table S8. Each base model included age and one sleep measure. The corresponding full model included an additional RAR measure. We used the change in adjusted *R*^2^ (Δ*AdjR*^2^) and the regression coefficient of the added RAR measure to assess its additional contribution.

Model pairings were specified a priori, based on the expected relationship between the behavioural outcome, the sleep parameter, and the aspect of rest-activity organisation represented by the RAR measure. For example, M10 was included in models of social withdrawal because daytime activity levels were hypothesised to relate to social engagement. IS and IV were included in models involving sleep fragmentation because they reflect the regularity and fragmentation of activity across days. In the ECHO cohort, hierarchical regression analyses focused on SCQ scores. Consistent with the SSP analyses, SCQ was paired with sleep maintenance efficiency (SME) and M10 because autism-related traits have been linked to both sleep continuity and daytime activity organisation, and SCQ provided the closest phenotypic analogue to autism-related measures available in SSP. A single model was specified in the 22q11.2DS cohort because the regression sample (*n* = 37) was too small to support a family of models after correction for multiple comparisons, and the SCQ, as a measure of autism-related traits, was the outcome most directly comparable with the autism-related measures in SSP. The full list of prespecified model pairings and their rationale is provided in Supplementary Table S1.

We used ordinary least-squares regression in SSP. In the ECHO cohort, SCQ scores were log-transformed using log(Y + 1) because of positive skew in their distribution. Heteroscedasticity-consistent HC3 standard errors were used throughout. Confidence intervals were estimated from 2,000 bootstrap resamples. The 2.5th and 97.5th percentiles of the bootstrap distributions defined the 95% percentile intervals.

Sensitivity analyses of significant findings included additional adjustment for sex and for ADHD symptoms in both cohorts, to examine whether associations were explained by co-occurring ADHD: in SSP, using the CBCL DSM-5-oriented ADHD scale, and in the 22q11.2DS cohort, using the CAPA ADHD symptom count. The remaining sensitivity analyses addressed cohort-specific concerns. In SSP, where sleep-affecting medication was more common (48.6% of CYP with autism, compared with 17.4% of CYP with 22q11.2DS; Table 1), we restricted analyses to participants taking no medication or only non-sleep-affecting medication. We also substituted relative amplitude (RA) for M10 to test whether the association was specific to daytime activity or extended to overall rest-activity rhythm amplitude (Supplementary Table S5). In the ECHO cohort, we additionally adjusted for FSIQ, which was available only in this cohort. We repeated the primary model using untransformed SCQ scores to check that the result did not depend on the log transformation, which was applied only in that cohort.

**Table 1:** Participant characteristics.

|  | **SSP Cohort** |  | **ECHO cohort** |  |
|  | Autism | Siblings | 22q11.2DS | Siblings |
|---|---|---|---|---|
| *n* | 74 | 64 | 46 | 26 |
| Age (in years), mean (SD) | 13.3 (2.0) | 12.8 (2.2) | 14.2 (3.5) | 12.8 (3.7) |
| Age range | 10–17 | 10–17 | 7–19 | 7–19 |
| Male/Female, *n* | 63/11 | 35/29 | 21/25 | 13/13 |
| Medication, *n* (%) |  |  |  |  |
| None | 21 (28.4) | 31 (48.4) | 28 (60.9) | 20 (76.9) |
| Sleep-affecting | 36 (48.6) | 19 (29.7) | 8 (17.4) | 2 (7.7) |
| Non-sleep-affecting | 8 (10.8) | 8 (12.5) | 4 (8.7) | 1 (3.8) |
| Borderline | 3 (4.1) | 4 (6.2) | – | – |
| No record | 6 (8.1) | 2 (3.1) | 6 (13.0) | 3 (11.5) |
| Psychiatric profile, *n*/*N* (%) |  |  |  |  |
| Indicative ASD (SCQ ≥ 15) | – | – | 15/40 (37.5) | 0/18 (0.0) |
| ADHD | 42/74 (56.8) | 22/64 (34.4) | 14/46 (30.4) | 1/22 (4.5) |
| Anxiety disorder | 26/74 (35.1) | 17/64 (26.6) | 12/46 (26.1) | 1/25 (4.0) |
| Oppositional defiant disorder | 6/74 (8.1) | 5/64 (7.8) | 5/46 (10.9) | 0/22 (0.0) |

SSP participants came from 83 families, 55 of which contributed both a CYP with autism and a sibling. Participants in the ECHO cohort came from 50 families, 20 of which contributed both a CYP with 22q11.2DS and a sibling. Age was missing for three CYP with 22q11.2DS and one sibling. Borderline medication was not coded in the ECHO cohort. Medication-free subsample: no medication or non-sleep-affecting medication only.
In the ECHO cohort, indicative ASD was defined as an SCQ score of 15 or above, and ADHD and oppositional defiant disorder were derived from the CAPA. No participant met criteria for a mood or obsessive-compulsive disorder. Psychiatric measures were taken from the ECHO assessment closest in time to the actigraphy (median 4.5 months for CYP with 22q11.2DS). Denominators vary because of missing data; one sibling had no psychiatric data.

## 3 Results

### 3.1 Participant Characteristics

The SSP sample comprised 74 CYP with autism and 64 siblings. Age did not differ between affected participants and siblings (family-adjusted p = .113). CYP with autism were more frequently male and less frequently medication-free than siblings. The ECHO cohort comprised 46 CYP with 22q11.2DS and 26 siblings. Demographic and medication characteristics for both cohorts are presented in Table 1.

### 3.2 Sleep and RAR Group Comparisons

In SSP, no sleep or RAR measure differed between CYP with autism and siblings after FDR correction (Table 2). This was consistent across the primary group comparisons, family-adjusted models (all *q ≥ .*22), and within-family paired analyses of the 55 pairs of CYP with autism and their siblings (all *q ≥ .*29; Supplementary Table S2). Nominal differences were observed for awakenings per sleep hour and sleep maintenance efficiency, but these did not survive correction and were attenuated following adjustment for sex (all *q ≥ .*69).

**Table 2:** Summary of sleep & RAR metrics for SSP and ECHO cohorts. Values are presented as mean *±* SD or percentages. P-values with effect sizes are shown for within-cohort comparisons.

|  | **SSP Cohort (***N* = 138**)** |  |  | **ECHO Cohort (***N* = 72**)** |  |  |
| **Variable** | **Autism** (*n* = 74) | **Sib** (*n* = 64) | *p* **[ES]** | **22q** (*n* = 46) | **Sib** (*n* = 26) | *p* **[ES]** |
|---|---|---|---|---|---|---|
| ***Objective Sleep*** |  |  |  |  |  |  |
| SPT (mins) | 526.43 ± 61.48 | 523.05 ± 47.94 | .883 [.013] | 565.85 ± 39.60 | 528.38 ± 48.85 | **.004 [.343]** |
| TST (mins) | 436.01 ± 60.50 | 439.93 ± 42.25 | 0.505 [.057] | 514.75 ± 37.26 | 481.14 ± 46.43 | **.005 [.333]** |
| WASO (mins) | 90.21 ± 33.34 | 83.50 ± 28.54 | .399 [.072] | 51.77 ± 17.77 | 47.92 ± 13.40 | .446 [.090] |
| Awakening Index (AI) | 1.97 ± 0.72 | 1.75 ± 0.65 | .092 [.144] | 0.99 ± 0.45 | 1.02 ± 0.47 | .792 [.032] |
| SME (%) | 82.91 ± 5.85 | 84.45 ± 4.83 | .231 [.102] | 91.08 ± 2.86 | 91.09 ± 2.38 | .828 [.026] |
| ***RAR – NPCRA*** |  |  |  |  |  |  |
| IV | 0.30 ± 0.07 | 0.29 ± 0.07 | .438 [.066] | 0.56 ± 0.08 | 0.52 ± 0.07 | .076 [.210] |
| IS | 0.44 ± 0.12 | 0.44 ± 0.14 | .669 [.037] | 0.23 ± 0.08 | 0.25 ± 0.05 | .248 [.137] |
| M10 | 80.64 ± 15.43 | 81.32 ± 14.43 | .592 [.046] | 326.83 ± 145.29 | 420.96 ± 145.30 | **.010 [.305]** |
| L5 | 3.21 ± 1.66 | 2.86 ± 1.10 | .610 [.044] | 9.51 ± 3.46 | 9.87 ± 3.46 | .554 [.070] |
| RA | 0.92 ± 0.04 | 0.93 ± 0.03 | .344 [.081] | 0.93 ± 0.03 | 0.94 ± 0.03 | .113 [.187] |
| M10 midpoint | 14:46:26 | 14:42:08 | .981 [.022] | 14:57:34 | 14:51:35 | .667 [.054] |
| L5 midpoint | 03:26:26 | 03:20:20 | .423 [.078] | 03:48:06 | 03:31:20 | .164 [.127] |

*Note.* Bold values indicate statistical significance (*p* < 0.05). ES, Effect Size (*r* for Mann–Whitney *U* / Wilcoxon test, or circular statistic test statistic where noted); SPT, Sleep Period Time; TST, Total Sleep Time; WASO, Wake After Sleep Onset; SME, Sleep Maintenance Efficiency; NPCRA, Non-Parametric Circadian Rhythm Analysis; IV, Intradaily Variability; IS, Interdaily Stability; M10, most active 10-hour period; L5, least active 5-hour period; RA, Relative Amplitude; *U*<sup>2</sup>, Watson's *U*<sup>2</sup> test statistic.

Among SSP siblings, those with parent-reported ADHD (*n* = 22) had more awakenings per sleep hour (*β* = 0.45, *p* = .042) and higher L5 (*β* = 0.45, *p* = .018) than those without (*n* = 42). When siblings with ADHD were excluded, CYP with autism had more awakenings per sleep hour than siblings (*β* = 0.49, *q* = .021), with smaller differences in SME, L5 and RA (*q* = .060). No measure differed after adjustment for ADHD diagnosis (all *q ≥ .*54; Supplementary Table S7), or when both groups were restricted to participants without ADHD (32 CYP with autism and 42 siblings; all *q ≥ .*56).

The ECHO cohort showed a different pattern (Table 2). CYP with 22q11.2DS had longer sleep period time (SPT), longer total sleep time (TST), and lower mean activity during the most active 10-hour period (M10) than siblings. No significant group differences were observed for sleep maintenance efficiency (SME), wake after sleep onset (WASO), awakenings per sleep hour (AI), interdaily stability (IS), relative amplitude (RA), L5, or the timing measures.

Age-adjusted mixed models accounting for family membership confirmed longer SPT (*β* = 0.92, *q < .*001) and TST (*β* = 0.89, *q < .*001) and lower M10 (*β* = *−*0.39, *q* = .039) in CYP with 22q11.2DS. Within-family comparisons of the 20 participant–sibling pairs showed differences in the same direction, but none survived FDR correction (all *q ≥* .079; Supplementary Table S3).

Within the ECHO cohort, participants with indicative ASD (*n* = 15) and without (*n* = 25) did not differ on any sleep or RAR measure after FDR correction (all *q ≥ .*35; Supplementary Table S4). Uncorrected differences were largest for longer TST (*r* = 0.38, *p* = .047) and SPT (*r* = 0.32, *p* = .094), an earlier L5 midpoint (*r* = *−*0.35, *p* = .065) and higher IS (*r* = 0.30, *p* = .118) in participants with indicative ASD. Participants with indicative ASD were more often male (10 of 15, compared with 9 of 25).

### 3.3 Sleep and RAR Measures Show Partial Separation

Among affected participants, sleep and RAR measures were related but not interchangeable (Figure 2). In SSP, correlations between sleep measures and RAR metrics ranged from negligible to strong depending on the specific measures examined. Interdaily stability (IS) and intradaily variability (IV) showed weak associations with sleep measures (*|ρ| ≤* 0.33), whereas M10 and the timing measures were largely unrelated to sleep (*|ρ| ≤* 0.12). In contrast, L5 was strongly associated with measures of sleep continuity (*|ρ|* = 0.74–0.83), and RA showed a similar pattern (*|ρ|* = 0.55–0.77).

**Figure 2:**
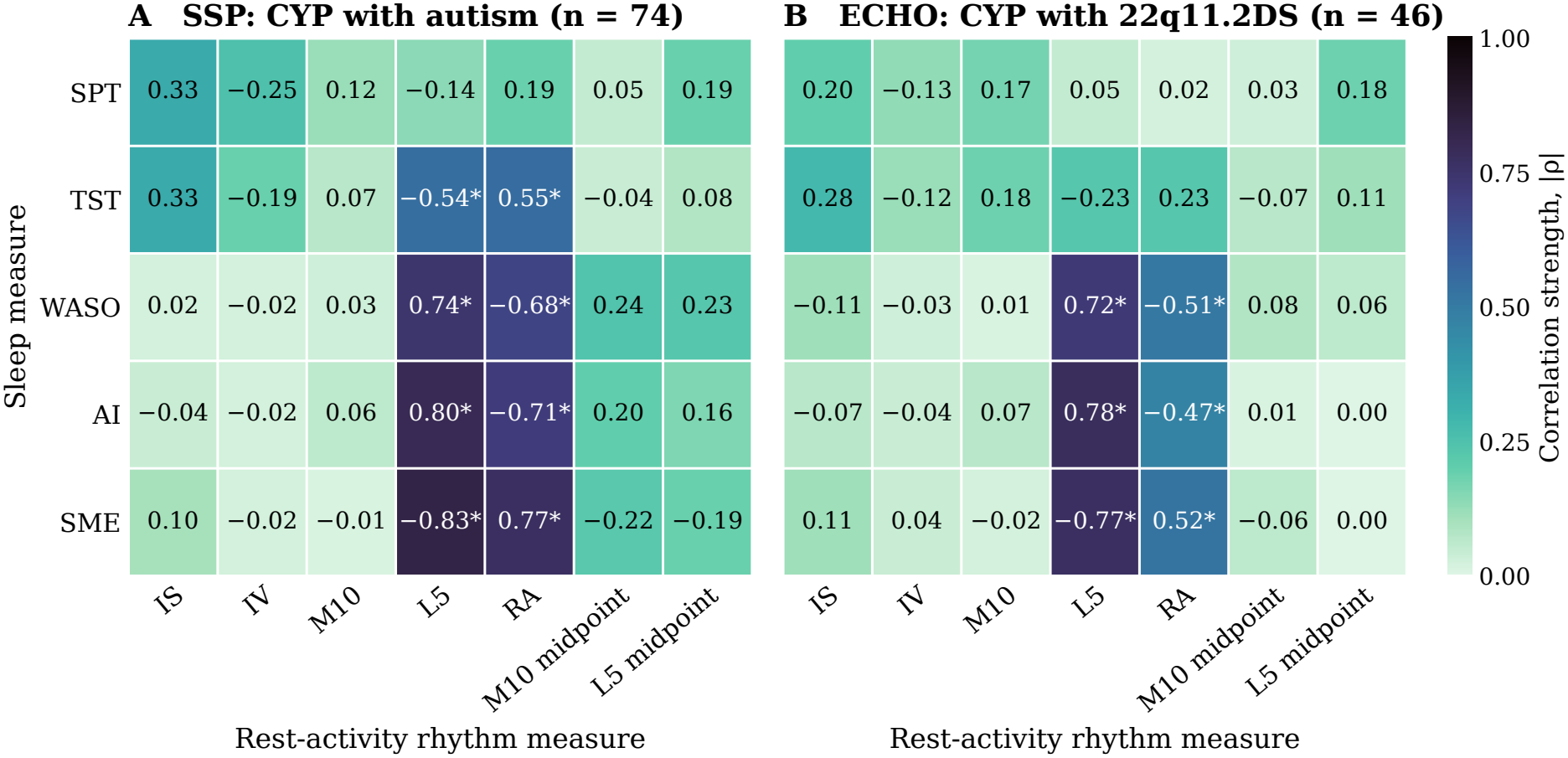
Spearman correlations between sleep and RAR measures in SSP and ECHO cohorts. Sleep measures: SPT = sleep period time; TST = total sleep time; WASO = wake after sleep onset; AI = awakenings per sleep hour; SME = sleep maintenance efficiency. RAR measures: IS = interdaily stability; IV = intradaily variability; M10 = mean activity during the most active 10-hour period; L5 = mean activity during the least active 5-hour period; RA = relative amplitude; M10 midpoint and L5 midpoint = clock time at the centre of the M10 and L5 periods.

A similar pattern was observed in the ECHO cohort. M10 and timing measures were again largely unrelated to sleep measures (*|ρ| ≤* 0.18), whereas IS and IV showed only weak associations with sleep measures (*|ρ| ≤* 0.28). L5 and RA were most strongly associated with measures of sleep fragmentation and maintenance (*|ρ|* = 0.47–0.78) (Figure 2).

To examine overlap at the participant level, sleep and RAR measures were clustered separately and agreement between the resulting participant assignments was quantified using the adjusted Rand index (ARI), where values of 1 indicate perfect agreement, 0 indicate chance-level agreement, and negative values indicate less agreement than expected by chance. Sleep-derived and RAR-derived cluster solutions showed acceptable stability and separation (Supplementary Table S6), indicating that the clustering solutions themselves were reliable. Despite this, agreement between sleep-based and RAR-based participant classifications was low in both SSP (ARI = -0.013, permutation p = 1.00) and 22q11.2DS (ARI = -0.005, permutation p = .55), Figure 3, indicating that sleep and RAR measures stratified participants differently. Together, these findings suggest that sleep and RAR capture related but non-identical aspects of daily activity patterns. Corresponding analyses in sibling groups are presented in Supplementary Figures S1 & S2 and Supplementary Table S6.

**Figure 3:**
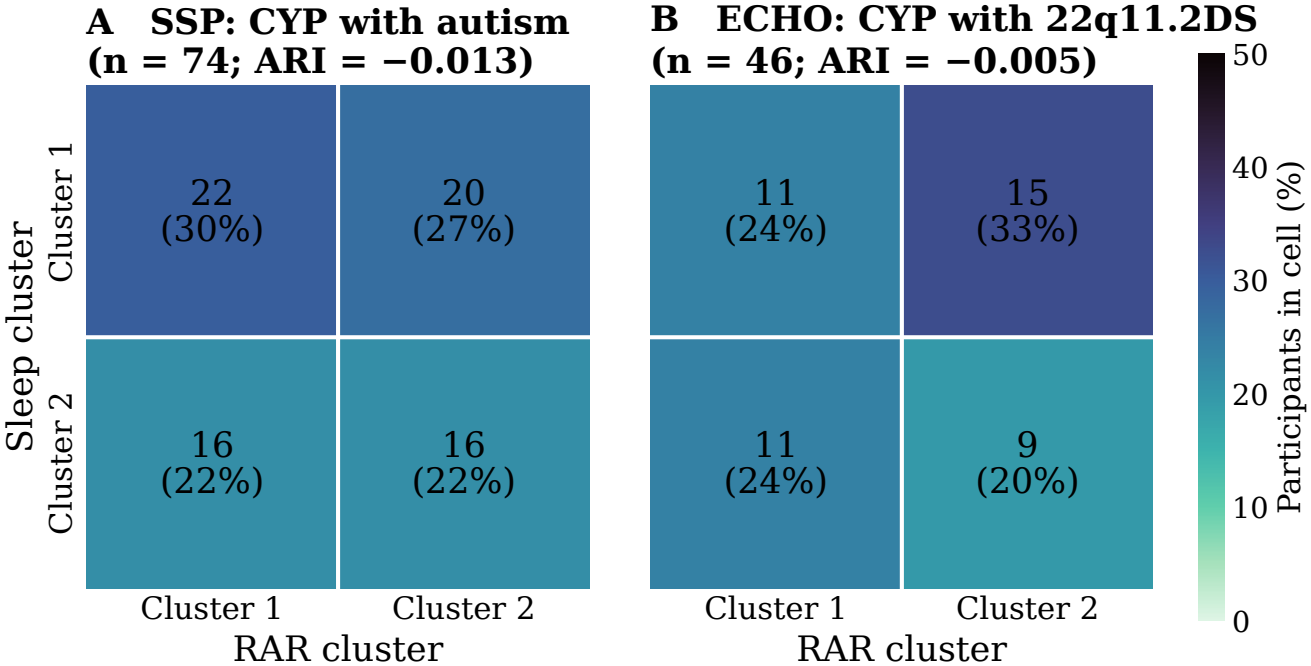
Separate Sleep and RAR metrics clustering for SSP cohort (left) and ECHO cohort (right)

### 3.4 Daytime Activity Adds Information Beyond Sleep Measures to Behavioural Outcomes

#### Simons Sleep Project (SSP Cohort)

The primary hierarchical regression analysis identified one model that survived false discovery rate (FDR) correction (Figure 4). Lower mean activity during the most active 10-hour period of the day (M10) was associated with greater ABC Social Withdrawal after accounting for age and total sleep time (TST). The base model explained little variance (*AdjR*^2^ = 0.003), whereas adding M10 increased adjusted explained variance by 0.093 (95% bootstrap CI 0.002-0.232). M10 was negatively associated with Social Withdrawal (*β* = *−*0.156, 95% bootstrap CI -0.255 to -0.060, p = .0026, q = .0156), indicating that lower daytime activity levels were associated with greater caregiver-reported social withdrawal.

**Figure 4:**
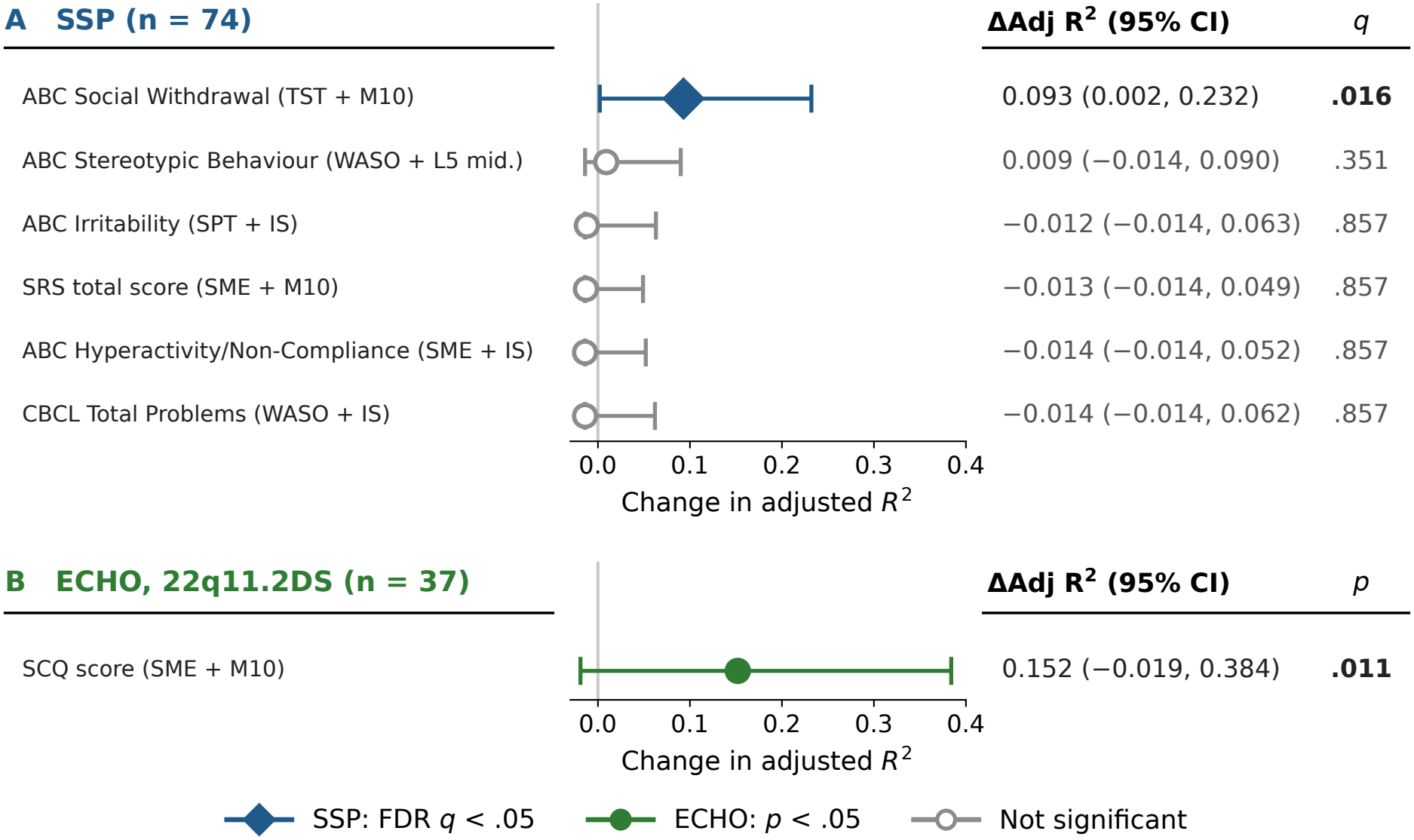
Additional behavioural variations explained by rest-activity rhythm (RAR) measures beyond age and sleep measures in the two cohorts. Labels show the sleep measure in the base model and the RAR measure added in the full model. Points show the change in adjusted *R*^2^ with 95% bootstrap confidence intervals; full results are reported in Table 3. Significance was assessed using HC3 standard errors for the added RAR coefficient, with FDR correction across the six SSP models; the ECHO cohort had a single prespecified model. Bootstrap intervals for Δ*AdjR*^2^ can extend below zero because adjusted *R*^2^ penalises the additional predictor.

**Table 3:**
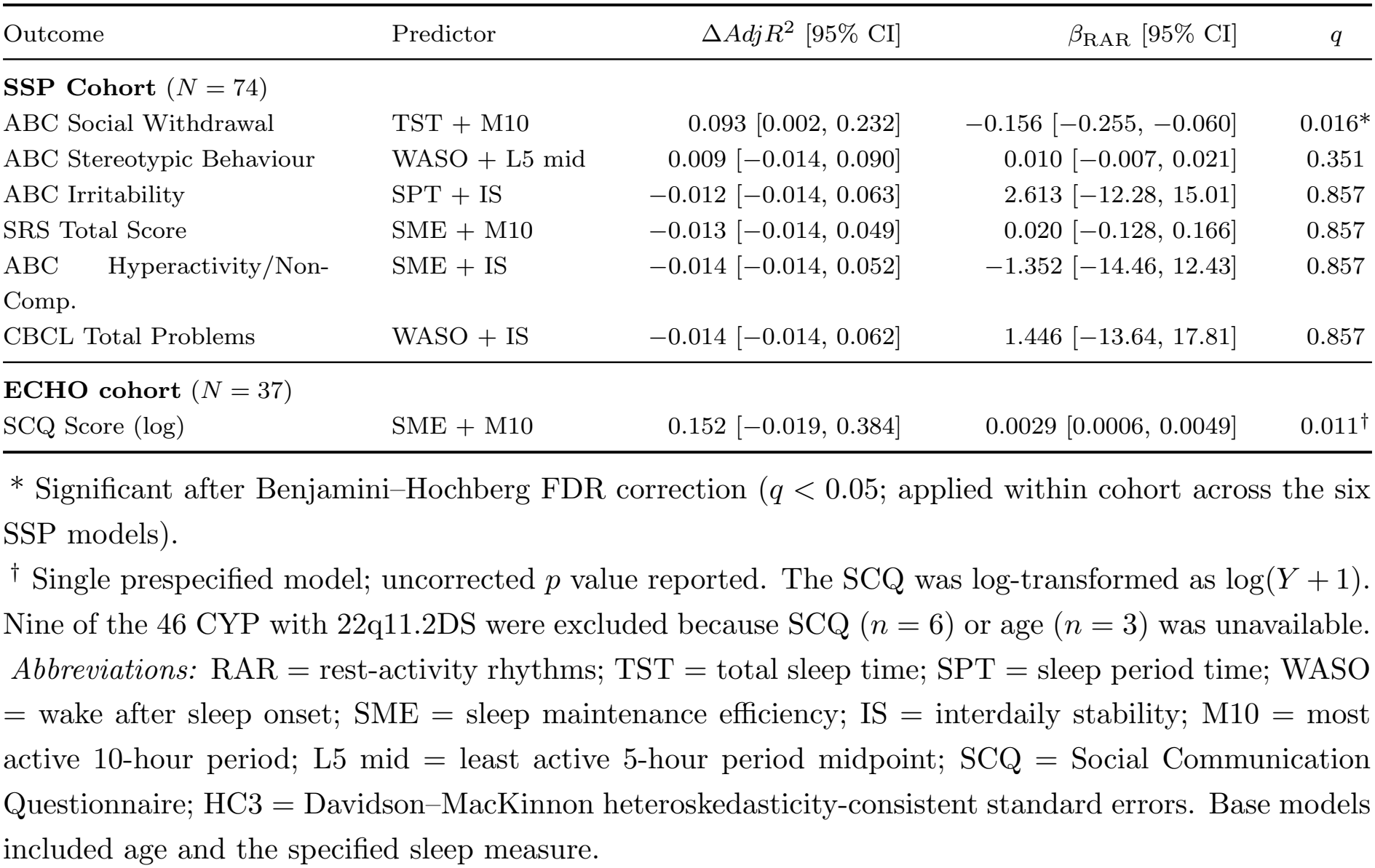
Additional contribution of RAR metrics beyond age and sleep measures. Δ*AdjR*^2^ values and 95% confidence intervals were derived from 2,000 bootstrap resamples. Models used HC3 robust standard errors (SSP) or log-transformed outcomes where appropriate (22q11.2DS).

| Outcome | Predictor | Δ*AdjR*<sup>2</sup> [95% CI] | *β*<sub>RAR</sub> [95% CI] | *q* |
|---|---|---|---|---|
| **SSP Cohort** (*N* = 74) |  |  |  |  |
| ABC Social Withdrawal | TST + M10 | 0.093 [0.002, 0.232] | −0.156 [−0.255, −0.060] | 0.016* |
| ABC Stereotypic Behaviour | WASO + L5 mid | 0.009 [−0.014, 0.090] | 0.010 [−0.007, 0.021] | 0.351 |
| ABC Irritability | SPT + IS | −0.012 [−0.014, 0.063] | 2.613 [−12.28, 15.01] | 0.857 |
| SRS Total Score | SME + M10 | −0.013 [−0.014, 0.049] | 0.020 [−0.128, 0.166] | 0.857 |
| ABC Hyperactivity/Non-Comp. | SME + IS | −0.014 [−0.014, 0.052] | −1.352 [−14.46, 12.43] | 0.857 |
| CBCL Total Problems | WASO + IS | −0.014 [−0.014, 0.062] | 1.446 [−13.64, 17.81] | 0.857 |
| **ECHO cohort** (*N* = 37) |  |  |  |  |
| SCQ Score (log) | SME + M10 | 0.152 [−0.019, 0.384] | 0.0029 [0.0006, 0.0049] | 0.011<sup>†</sup> |

\* Significant after Benjamini–Hochberg FDR correction (*q* < 0.05; applied within cohort across the six SSP models).
<sup>†</sup> Single prespecified model; uncorrected *p* value reported. The SCQ was log-transformed as log(*Y* + 1). Nine of the 46 CYP with 22q11.2DS were excluded because SCQ (*n* = 6) or age (*n* = 3) was unavailable.
*Abbreviations:* RAR = rest-activity rhythms; TST = total sleep time; SPT = sleep period time; WASO = wake after sleep onset; SME = sleep maintenance efficiency; IS = interdaily stability; M10 = most active 10-hour period; L5 mid = least active 5-hour period midpoint; SCQ = Social Communication Questionnaire; HC3 = Davidson–MacKinnon heteroskedasticity-consistent standard errors. Base models included age and the specified sleep measure.

Replacing M10 with RA did not explain additional variation (Δ*AdjR*^2^ = 0.016, *p* = .230). In a post hoc analysis excluding the three ABC Social Withdrawal items relating to inactivity, the association with M10 was similar (Δ*AdjR*^2^ = 0.070, 95% bootstrap CI *−*0.006 to 0.211; standardised *β* = *−*0.29, *p* = .010; Supplementary Table S5).

The association was unchanged after adjustment for sex (Δ*AdjR*^2^ = 0.093; *β* = *−*0.156, 95% bootstrap CI -0.258 to -0.057; p = .0035). In medication-free CYP with autism (n = 29), the effect size was similar to that observed in the full sample, although confidence intervals were wider because of the smaller sample size (*β* = *−*0.128, 95% bootstrap CI -0.266 to 0.016; p = .087; Supplementary Table S5).

The association remained after adjustment for ADHD symptoms (CBCL ADHD T-score: Δ*AdjR*^2^ = 0.122, *β* = *−*0.177, 95% bootstrap CI *−*0.275 to *−*0.080, *p < .*001) and for parent-reported ADHD diagnosis (Δ*AdjR*^2^ = 0.078, *p* = .004) (Supplementary Table S5).

No other primary SSP models survived FDR correction. Remaining models produced smaller and more uncertain effects (Table 3).

#### ECHO Cohort

In the prespecified model, age and sleep maintenance efficiency (SME) accounted for little variation in log-transformed SCQ scores (base *AdjR*^2^ = -0.022; *n* = 37). Inclusion of mean activity during the most active 10-hour period (M10) increased adjusted explained variance by 0.152 (Δ*AdjR*^2^ = 0.152, 95% bootstrap CI *−*0.019 to 0.384). Higher M10 was associated with higher SCQ scores (*β* = 0.0029, 95% bootstrap CI 0.0006 to 0.0049; standardised *β* = 0.59; *p* = .011). The association remained after additional adjustment for sex (Δ*AdjR*^2^ = 0.172, *p* = .002), for ADHD symptom count (Δ*AdjR*^2^ = 0.124, *p* = .030) and for FSIQ (Δ*AdjR*^2^ = 0.123, *p* = .024; *n* = 36). Results were similar using untransformed SCQ scores (Δ*AdjR*^2^ = 0.103, *p* = .042).

In exploratory models added after the primary analysis, no RAR measure explained additional variation in CAPA symptom counts, either with the pairings used in SSP (all *q ≥ .*92) or with the SCQ pairing (all *q ≥ .*81; Supplementary Table S9), providing no evidence that the M10 association extended beyond SCQ scores.

Overall, the hierarchical regression analyses in both cohorts indicated that selected RAR measures explained behavioural variation beyond that captured by sleep measures alone. Although the specific RAR measures and behavioural outcomes differed between cohorts, the findings suggest that aspects of 24-hour rhythmic organisation may capture information not fully reflected by sleep measures.

## 4 Discussion

This study examined whether wrist-worn wearable-derived rest-activity rhythm (RAR) measures explain behavioural variation beyond sleep measures in two neurodevelopmental-risk cohorts. Sleep and RAR measures captured related but distinct aspects of daily rhythmic organisation within both neurodevelopmental-risk cohorts, with little agreement between participant classifications derived independently from the two domains. In the Simons Sleep Project (SSP), lower mean activity during the most active 10-hour period of the day (M10) was associated with greater caregiver-reported social withdrawal after accounting for age and total sleep time. In the 22q11.2 deletion syndrome (ECHO) cohort, higher M10 explained additional variation in SCQ scores beyond age and sleep maintenance efficiency (SME). Previous studies have linked objective sleep and circadian-related characteristics with behavioural difficulties, social functioning, and emotional outcomes in children and adolescents with autism (Yavuz-Kodat et al., 2020b; Bangerter et al., 2020; Elkhatib Smidt et al., 2022), but relatively few studies have directly tested whether RAR measures explain behavioural variation after accounting for sleep measures.

In SSP, the association between M10 and social withdrawal remained after accounting for total sleep time, suggesting that daytime activity may provide information not captured by sleep duration alone. The effect was modest and the bootstrap confidence interval wide, although the association remained significant after correction for multiple comparisons within the primary analysis. It was similar after adjustment for sex, for ADHD symptoms and among medication-free participants. The association was also specific to M10; relative amplitude (RA), which combines daytime and nocturnal activity, showed no comparable association. M10 may reflect physical activity, environmental routines and individual preferences, and its relationship with social withdrawal also needs to be considered in light of the content of the behavioural measure. The ABC Social Withdrawal subscale includes items relating to inactivity and lethargy, which may overlap with aspects of daytime activity captured by M10. In a post hoc analysis excluding these items, the association was similar, indicating that it was not explained by them alone. However, the remaining items describe withdrawal rather than social engagement, and M10 was not associated with SRS scores. Studies using more direct measures of everyday social engagement, such as wearable sensors or daylong audio recordings (Black et al., 2020; Putnam et al., 2025), or ecological momentary assessment (Chen et al., 2025), would allow a more direct test of whether daytime activity relates to social behaviour itself.

The relationships between individual RAR and sleep measures differed across metrics. M10 was least related to sleep measures, IS and IV showed modest associations, and L5 and RA were more strongly related to measures of sleep fragmentation and maintenance. Previous studies have also reported modest associations between sleep parameters and measures of rest-activity organisation, including IS and M10 (Borisenkov et al., 2022; Walsh et al., 2025). Together with the near-absence of agreement between sleep-derived and RAR-derived participant classifications in both cohorts, despite stable cluster solutions, these findings indicate that sleep and RAR capture related but non-redundant aspects of daily rhythmic organisation. The weak correlations between M10 and sleep measures make it plausible that M10 could add information in behavioural models, although they do not explain why it did so.

SSP showed no significant group differences in sleep or RAR measures, which may partly reflect the characteristics of the comparison group. Previous actigraphy studies have reported differences in sleep duration, continuity and efficiency between children with autism and unrelated typically developing controls (Fadini et al., 2015; Yavuz-Kodat et al., 2020a), whereas CYP with autism in SSP were compared with their siblings, who were not excluded on the basis of other neurodevelopmental or psychiatric conditions. Within-family comparisons showed nominal evidence of greater sleep fragmentation among CYP with autism, but these differences did not survive correction for multiple comparisons and were attenuated after adjustment for sex. In post hoc analyses, sleep fragmentation appeared more closely associated with ADHD than autism: a higher awakening index in CYP with autism emerged only when siblings with ADHD were excluded, and was absent when both groups were restricted to participants without ADHD. Because more than half of the CYP with autism and a third of siblings had parent-reported ADHD, ADHD-related sleep fragmentation in both groups may account for much of the overlap in sleep and RAR measures between CYP with autism and their siblings. Shared familial and environmental influences may also have contributed.

The ECHO cohort showed a different pattern of group differences: CYP with the deletion had longer sleep duration and lower M10 than their siblings. The longer sleep duration is consistent with previous reports of altered sleep patterns in 22q11.2DS (Moulding et al., 2020; Donnelly et al., 2022; O’Hora et al., 2023). Less is known about rest-activity organisation in this population. Lower M10 may partly reflect fatigue, which is highly prevalent in adults with 22q11.2DS (Vergaelen et al., 2017) and would be consistent with the longer sleep duration observed here. Whether fatigue is similarly elevated in CYP with the deletion is less clear, and it was not assessed in the present study.

Within the ECHO cohort, higher M10 was associated with higher SCQ scores after accounting for age and SME, and the association remained after additional adjustment for sex, ADHD symptom count and FSIQ. This is notable given that CYP with 22q11.2DS had lower M10 than their siblings: reduced daytime activity may be a general feature of 22q11.2DS, while autism-related traits within the syndrome were accompanied by relatively higher daytime activity. When autism-related features were instead treated categorically, CYP with and without indicative ASD did not differ on any sleep or RAR measure after correction, although with 15 and 25 participants only large differences could have been detected. Because all participants in this comparison shared a main underlying genetic factor contributing to risk of neurodevelopmental and sleep difficulties, this null result provides no evidence that the differences between CYP with 22q11.2DS and their siblings were explained by co-occurring autism-related features.

One possible explanation for the association between M10 and SCQ scores is that repetitive motor behaviours, which are covered by SCQ items, contribute to wrist-actigraphy activity counts, although this could not be examined directly. Sleep may also relate differently to autism-related traits in this condition. In idiopathic autism, shorter sleep has been associated with greater social impairment (Veatch et al., 2017), whereas here CYP with 22q11.2DS slept longer than their siblings and sleep duration was not associated with SCQ scores. Relationships between sleep, daytime activity and autism-related traits may therefore differ in 22q11.2DS.

In SSP, M10 did not explain additional variation in SRS total score, so the association with autism-related traits observed in 22q11.2DS was not replicated with the closest available SSP measure. M10 was instead associated with ABC Social Withdrawal, an outcome that measures different behaviour from the SCQ: the subscale includes items on lethargy and inactivity, which would be expected to accompany lower daytime activity. This association also remained after adjustment for ADHD symptoms. M10 may therefore capture different behavioural features depending on the outcome and population, and the findings in the two cohorts do not support a single interpretation of daytime activity

Comparing the two cohorts separates findings that may generalise from those specific to one population. Two findings were consistent across idiopathic autism and 22q11.2DS: sleep and RAR measures were only partly related, with L5 and RA closely tied to sleep continuity and M10 and timing measures largely independent of it, and groupings of participants based on sleep and on RAR did not agree. Because these patterns held in cohorts with different aetiologies, devices and protocols, they are more likely to reflect how sleep and RAR measures relate in general than a feature of one condition or device. Other findings were cohort-specific: differences from siblings appeared only in 22q11.2DS, and although M10 explained additional outcome variation in both cohorts, the direction and outcome differed. What daytime activity amplitude indicates about behaviour may therefore depend on the population and outcome studied rather than reflecting a shared mechanism.

The findings suggest that considering rest-activity measures alongside sleep measures may provide a more complete account of daily rhythmic organisation in neurodevelopmental populations. RAR measures explained additional variation in only two of the seven prespecified models. M10 explained behavioural variation beyond sleep measures in one model in each cohort, although the direction of association, behavioural outcomes and accompanying sleep measures differed between cohorts. These findings do not establish the clinical utility of M10 or its value for assessing individual behavioural characteristics. Further studies in larger cohorts are needed to determine whether these associations are consistent and how they relate to behavioural functioning.

### 4.1 Limitations

Several limitations should be considered. The cross-sectional design precludes conclusions about the direction of the observed associations, while caregiver-reported behavioural measures may not fully capture participants’ experiences. In SSP, the use of siblings rather than unrelated typically developing controls limits the interpretation of group differences, particularly because parent-reported ADHD (34.4%) and anxiety disorders (26.6%) were common among SSP siblings (Table 1). The cohorts also differed in participant characteristics, behavioural measures, devices and monitoring protocols, limiting direct comparisons across populations. In the ECHO cohort, psychiatric measures were taken from the assessment closest in time to the actigraphy, but for 7 of the 46 CYP with 22q11.2DS this assessment was more than a year before the sleep recording. This matters less for the SCQ, which asks about lifetime and early-childhood behaviour, than for the CAPA, which records recent symptoms, so for these participants the ADHD symptom count may not reflect symptoms at the time of the recording. SSP families were volunteers from a research registry, and both cohorts may therefore not be representative of the wider populations of CYP with autism or with 22q11.2DS. Finally, the relatively modest regression sample sizes, particularly in the ECHO cohort, and the wide confidence intervals warrant caution when interpreting these associations, most of which did not survive correction for multiple comparisons.

## 5 Conclusion

Wearable-derived sleep and rest-activity rhythm (RAR) measures captured related but distinct aspects of daily rhythmic organisation in CYP with autism and CYP with 22q11.2 deletion syndrome. Across both cohorts, mean activity during the most active 10-hour period of the day (M10) explained behavioural variation beyond what sleep measures capture. However, the direction of association and behavioural outcomes differed between cohorts. These findings suggest that aspects of daytime activity organisation may provide information not reflected by nocturnal sleep characteristics alone. Considering RAR alongside sleep measures may therefore offer a more complete account of behavioural variation in neurodevelopmental-risk populations. Further work is needed to establish the reproducibility, longitudinal relevance, and potential clinical significance of these associations.

## Data Availability

Data are available from through the original owners laid down procedures

## Declarations

### Ethics approval and consent to participate

SSP was collected under the SPARK protocol (WCG IRB Protocol 20151664) and distributed via SFARI Base, and ECHO under NHS South East Wales Research Ethics Committee approval (09/WSE04/22). This secondary analysis needed no separate approval.

### Consent for publication

Not applicable.

### Availability of data and materials

Data availability is subject to the governance and data-sharing arrangements of the contributing cohorts.

### Competing interests

The authors declare no competing interests.

### Funding

The lead author received a UKRI-EPSRC Doctoral Studentship through the Centre for Doctoral Training, Digital Health and Care, University of Bristol, United Kingdom. This study was a secondary analysis of existing data. The original ECHO research programme was supported by by the Baily Thomas Charitable Trust (5196-8188; 2315/1), The Waterloo Foundation (WF918-1234; 506926), Wellcome Trust (ISSF; 226709/Z/22/Z; 102003/Z/13/Z; 227882/Z/23/Z), National Institute of Mental Health (U01MH119758; 5U01MH101724), Medical Research Council (MR/S037667/1; MR/W028395/1; MR/T033045/1; MR/N022572/1; MR/L011166/1; MR/P005748/1), and the Medical Research Foundation (C0465). The funders had no role in the analysis, interpretation or decision to publish.

### Authors’ contributions

Abiola Saka (Conceptualization, data curation; Original draft [lead], Writing – review & editing), Zahraa Abdallah (Writing - review & editing, supervision), Marianne B.M. van den Bree (Writing - review & editing, supervision), Matt Jones (Writing - review & editing, supervision), Jessica Hall (Data coordination; Writing - edit& review), Josephine Haddon (Data curation; Writing - review), Hayley Moulding (Data curation)

## Acknowledgements

We are deeply grateful to the Simons Foundation Autism Research Initiative, SFARI, and the Cardiff rare genEtic Variant ResearCH PrOgramme (ECHO) for making the dataset available.

## Notes

### Competing Interest Statement

The authors have declared no competing interest.

### Author Declarations

SSP was collected under the SPARK protocol (WCG IRB Protocol 20151664) and distributed via SFARI Base, and ECHO under NHS South East Wales Research Ethics Committee approval (09/WSE04/22)

### Summary of Updates

In the 22q11.2DS cohort, autism-trait and psychiatric data now come from the assessment closest in time to actigraphy, and the affected analyses and tables have been updated (regression n = 37). We added sensitivity analyses for ADHD (both cohorts) and IQ (22q11.2DS), a post hoc item-level analysis of the social withdrawal measure, regression models in SSP siblings, and exploratory models of psychiatric symptom counts in 22q11.2DS. Parent-reported diagnoses are now reported for SSP. The abstract, discussion and limitations were revised

