## Supplementary materials for "Integrating analysis of both rest-activity rhythms and sleep enriches associations between actigraphy and psychiatric symptoms in idiopathic autism and 22q11.2 deletion syndrome"


### Contents



- Figure S1. Spearman correlations between sleep and RAR measures in siblings
- Figure S2. Separate sleep and RAR clustering in siblings
- Table S1. Sleep-RAR-outcome pairings and their rationale
- Table S2. Mixed-model and within-family comparisons of sleep and RAR measures in SSP
- Table S3. Mixed-model and within-family comparisons of sleep and RAR measures in the 22q11.2DS cohort
- Table S4. Exploratory comparison of CYP with 22q11.2DS with and without indicative ASD
- Table S5. Sensitivity analyses for the association between M10 and ABC Social Withdrawal
- Table S6. Cluster quality and agreement in affected participants and siblings
- Table S7. SSP group comparisons with adjustment for ADHD
- Table S8. Hierarchical regression models in SSP siblings
- Table S9. Exploratory models of CAPA symptom counts in CYP with 22q11.2DS

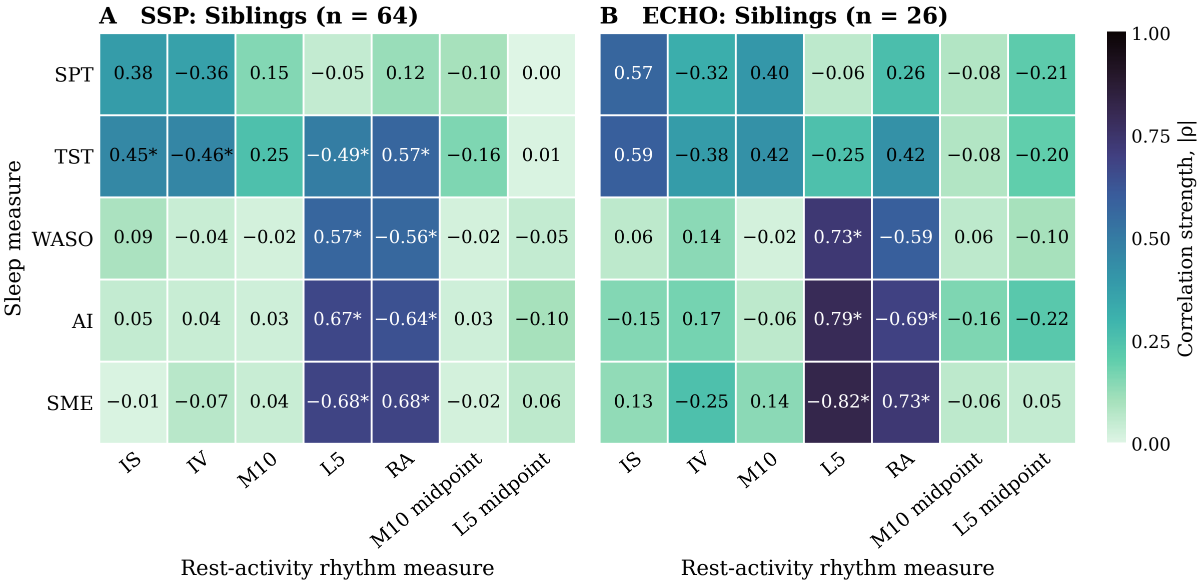


Figure S1: Spearman correlations between sleep and RAR measures in siblings in the SSP and ECHO cohorts. Cell values are Spearman $\rho$; colour intensity shows correlation strength ($|\rho|$). * FDR-adjusted $q < .05$. Abbreviations as in Figure 2 of the main text.

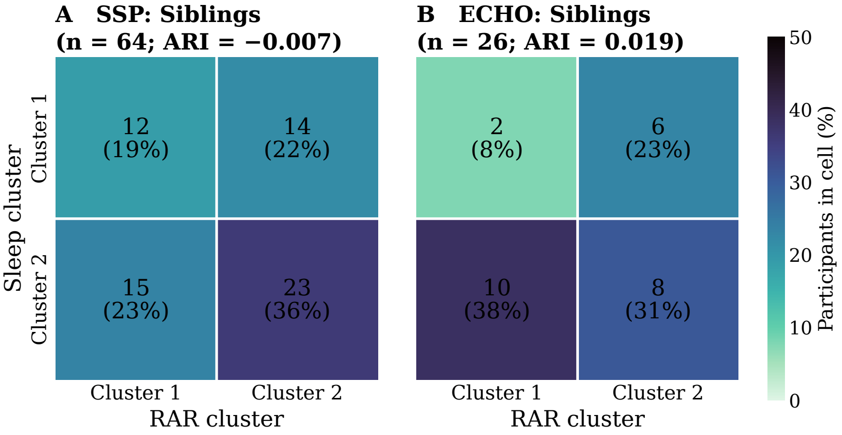


Figure S2: Separate sleep and RAR clustering in siblings for the SSP cohort (left) and ECHO cohort (right). Cells show the number (percentage) of siblings assigned to each combination of sleep-derived and RAR-derived clusters.

Table S1: Sleep-RAR-outcome pairings and their rationale. In the 22q11.2DS cohort, SCQ scores were modelled using the SRS total pairing (SME + M10).

| SSP outcome | Sleep | RAR | Rationale |
|---|---|---|---|
| ABC Social Withdrawal | TST | M10 | Withdrawal reflects reduced daytime engagement; lower rest-activity amplitude and sleep-circadian disruption have been linked to withdrawal-related difficulties (Lyall et al., 2018; Yavuz-Kodat et al., 2020). |
| SRS total (SCQ) | SME | M10 | Social responsiveness has been associated with sleep difficulties in autism; SME and M10 capture sleep consolidation and daytime activity, respectively (Veatch et al., 2017). |
| CBCL total problems | WASO | IS | Broad emotional and behavioural problems have been associated with sleep disruption and circadian irregularity (Mazurek and Sohl, 2016; Yavuz-Kodat et al., 2020; Lyall et al., 2018). |
| ABC Stereotypic Behaviour | WASO | L5 midpoint | Stereotypic behaviour has been linked to disturbances in sleep continuity and sleep timing in children with autism (Hundley et al., 2016; Yavuz-Kodat et al., 2020). |
| ABC Hyperactivity/ Non-Compliance | SME | IS | Hyperactivity and attention difficulties have been associated with poorer sleep quality and less regular daily rhythms (Mazurek and Sohl, 2016). |
| ABC Irritability | SPT | IS | Irritability has been associated with disrupted sleep and circadian functioning in children with autism (Mazurek and Sohl, 2016; Yavuz-Kodat et al., 2020). |

Table S2: Mixed-model and within-family comparisons of sleep and RAR measures between CYP with autism and siblings in SSP. $\beta$: standardised group coefficient (autism minus sibling) from linear mixed models with age as a covariate and a random intercept for family. Paired tests use 55 within-family pairs; median difference is autism minus sibling.

| | Paired | | | Age-adjusted | | | Age + sex | |
|---|---|---|---|---|---|---|---|---|
| Measure | Median diff. | $r$ | $p$ | $\beta$ | $p$ | $q$ | $\beta$ | $p$ |
| SPT (min) | 8.84 | 0.06 | .706 | 0.08 | .574 | .821 | 0.23 | .128 |
| TST (min) | −19.30 | −0.17 | .276 | −0.05 | .741 | .839 | 0.15 | .311 |
| WASO (min) | 1.93 | 0.19 | .209 | 0.21 | .162 | .393 | 0.13 | .424 |
| AI | 0.15 | 0.32 | .040 | 0.32 | .018 | .220 | 0.18 | .201 |
| SME (%) | −0.97 | −0.31 | .049 | −0.28 | .052 | .289 | −0.15 | .333 |
| IS | −0.03 | −0.06 | .706 | 0.13 | .269 | .538 | 0.13 | .298 |
| IV | 0.004 | 0.06 | .675 | −0.01 | .939 | .939 | −0.05 | .705 |
| M10 | −0.92 | −0.07 | .639 | 0.07 | .616 | .821 | 0.05 | .715 |
| L5 | 0.08 | 0.24 | .121 | 0.27 | .072 | .289 | 0.12 | .462 |
| RA | −0.01 | −0.26 | .095 | −0.19 | .164 | .393 | −0.07 | .646 |
| M10 midpoint (min) | −15.98 | −0.21 | .186 | −0.04 | .769 | .839 | −0.09 | .597 |
| L5 midpoint (min) | −4.35 | −0.06 | .712 | −0.05 | .474 | .812 | −0.06 | .430 |

FDR-adjusted $q$ for the paired Wilcoxon tests ranged from .294 to .712. FDR-adjusted $q$ for the age- and sex-adjusted models was $\geq .69$ for all measures. Models with additional adjustment for ADHD are reported in Table S7.

Table S3: Mixed-model and within-family comparisons of sleep and RAR measures between CYP with 22q11.2DS and siblings. $\beta$: standardised group coefficient (22q11.2DS minus sibling) from linear mixed models with age as a covariate and a random intercept for family. Paired tests use 20 within-family pairs; median difference is 22q11.2DS minus sibling.

| | Paired | | | Age-adjusted | | | Age + sex | |
|---|---|---|---|---|---|---|---|---|
| Measure | Median diff. | $r$ | $p$ | $\beta$ | $p$ | $q$ | $\beta$ | $p$ |
| SPT (min) | 38.51 | 0.60 | .017 | 0.92 | $<.001$ | $<.001$ | 0.90 | $<.001$ |
| TST (min) | 29.76 | 0.65 | .009 | 0.89 | $<.001$ | $<.001$ | 0.88 | $<.001$ |
| WASO (min) | −3.68 | −0.22 | .409 | −0.03 | .847 | .924 | 0.00 | .998 |
| AI | −0.22 | −0.51 | .044 | −0.28 | .165 | .283 | −0.21 | .298 |
| SME (%) | 0.66 | 0.56 | .027 | 0.31 | .080 | .191 | 0.25 | .200 |
| IS | −0.018 | −0.10 | .681 | 0.01 | .963 | .963 | 0.01 | .978 |
| IV | 0.037 | 0.54 | .033 | 0.36 | .051 | .152 | 0.40 | .033 |
| M10 | −101.48 | −0.56 | .027 | −0.39 | .010 | .039 | −0.38 | .011 |
| L5 | −0.62 | −0.32 | .216 | −0.11 | .614 | .737 | −0.06 | .761 |
| RA | −0.009 | −0.21 | .430 | −0.09 | .567 | .737 | −0.13 | .453 |
| M10 midpoint (min) | −9.58 | −0.06 | .841 | −0.08 | .569 | .737 | −0.12 | .439 |
| L5 midpoint (min) | 11.33 | 0.43 | .097 | 0.32 | .096 | .191 | 0.29 | .134 |

Mixed models included 68 participants with recorded age (43 with 22q11.2DS, 25 siblings) from 46 families. In families with more than one sibling, sibling values were averaged before pairing. FDR-adjusted $q$ for the paired Wilcoxon tests ranged from .079 to .841. FDR-adjusted $q$ for the age- and sex-adjusted models was $<.001$ for SPT and TST, .046 for M10, and $\geq .099$ for all other measures.

Table S4: Exploratory comparison of sleep and RAR measures between CYP with 22q11.2DS with and without indicative ASD (SCQ $\geq$ 15). Values are mean $\pm$ SD; midpoints are mean clock times. $r$: rank-biserial correlation from Mann–Whitney $U$ tests (positive values indicate higher values in participants with indicative ASD).

| Measure | Indicative ASD ($n = 15$) | No indicative ASD ($n = 25$) | $r$ | $p$ | $q$ |
| --- | --- | --- | --- | --- | --- |
| SPT (min) | $584.65 \pm 47.25$ | $555.94 \pm 34.19$ | 0.32 | .094 | .351 |
| TST (min) | $533.70 \pm 34.88$ | $504.39 \pm 37.98$ | 0.38 | .047 | .351 |
| WASO (min) | $51.61 \pm 18.12$ | $52.22 \pm 19.99$ | 0.03 | .889 | .911 |
| AI | $0.95 \pm 0.43$ | $1.00 \pm 0.50$ | −0.02 | .911 | .911 |
| SME (%) | $91.46 \pm 2.55$ | $90.82 \pm 3.37$ | 0.05 | .823 | .911 |
| IS | $0.26 \pm 0.09$ | $0.21 \pm 0.06$ | 0.30 | .118 | .351 |
| IV | $0.57 \pm 0.08$ | $0.56 \pm 0.08$ | 0.09 | .635 | .911 |
| M10 | $342.53 \pm 148.62$ | $289.38 \pm 131.97$ | 0.22 | .264 | .528 |
| L5 | $9.92 \pm 4.70$ | $8.96 \pm 2.82$ | 0.03 | .889 | .911 |
| RA | $0.94 \pm 0.02$ | $0.93 \pm 0.04$ | 0.08 | .675 | .911 |
| M10 midpoint | 14:44 | 15:20 | −0.28 | .146 | .351 |
| L5 midpoint | 03:43 | 03:56 | −0.35 | .065 | .351 |

Exploratory analysis. Six CYP with 22q11.2DS without SCQ data were excluded. $q$: Benjamini–Hochberg FDR across the 12 measures. Participants with indicative ASD were more often male (10/15 vs 9/25).

Table S5: Sensitivity analyses for the association between M10 and ABC Social Withdrawal in CYP with autism. All models include TST; additional covariates are listed for each model. Coefficients are unstandardised unless stated; CIs are from 2,000 bootstrap resamples; $p$ values use HC3 standard errors.

| Model | $n$ | Base $R^2_{\text{adj}}$ | $\Delta R^2_{\text{adj}}$ (95% CI) | $\beta$ (95% CI) | Std. $\beta$ | $p$ |
|---|---|---|---|---|---|---|
| Primary | 74 | 0.003 | 0.093 (0.002, 0.232) | −0.156 (−0.255, −0.060) | −0.32 | .0026 |
| *Additional covariates* | | | | | | |
| Adding sex | 74 | −0.009 | 0.093 (0.001, 0.236) | −0.156 (−0.258, −0.057) | −0.32 | .0035 |
| Adding CBCL ADHD T-score | 74 | 0.046 | 0.122 (0.013, 0.272) | −0.177 (−0.275, −0.080) | −0.37 | .0006 |
| Adding ADHD diagnosis | 74 | 0.035 | 0.078 (−0.004, 0.213) | −0.145 (−0.244, −0.048) | −0.30 | .0044 |
| Adding age | 74 | 0.104 | 0.032 (−0.012, 0.164) | −0.109 (−0.225, 0.010) | −0.23 | .086 |
| Adding age and CBCL ADHD T-score | 74 | 0.147 | 0.053 (−0.010, 0.192) | −0.133 (−0.243, −0.014) | −0.27 | .035 |
| *Sample and predictor* | | | | | | |
| Medication-free | 29 | 0.017 | 0.065 (−0.036, 0.326) | −0.128 (−0.266, 0.016) | −0.31 | .087 |
| RA in place of M10 | 74 | 0.003 | 0.016 (−0.014, 0.163) | −37.11 (−84.38, 30.95) | −0.19 | .230 |
| *Item subsets of ABC Social Withdrawal (post hoc)* | | | | | | |
| Social items (13) | 74 | −0.006 | 0.070 (−0.006, 0.211) | −0.116 (−0.203, −0.035) | −0.29 | .0096 |
| Social items (13), adding age | 74 | 0.087 | 0.018 (−0.013, 0.141) | −0.076 (−0.172, 0.023) | −0.19 | .150 |
| Inactivity items (3) | 74 | 0.039 | 0.123 (0.009, 0.277) | −0.040 (−0.068, −0.014) | −0.36 | .0048 |
| Inactivity items (3), adding age | 74 | 0.108 | 0.065 (−0.009, 0.220) | −0.033 (−0.064, −0.003) | −0.30 | .048 |

ADHD diagnosis: parent-reported. Inactivity items: ABC items 3, 32 and 53; social items: the remaining 13 items of the 16-item subscale. Medication-free: participants taking no medication or only medication not expected to affect sleep.

Table S6: Cluster quality and agreement for sleep-only and RAR-only clustering solutions, in affected participants and siblings.

| | Stability (Jaccard) | | Silhouette | | Agreement | |
|---|---|---|---|---|---|---|
| Group | Sleep | RAR | Sleep | RAR | ARI | Perm. $p$ |
| SSP, CYP with autism ($n = 74$) | 0.80–0.85 | 0.80–0.82 | 0.37 | 0.25 | −0.013 | 1.00 |
| ECHO, CYP with 22q11.2DS ($n = 46$) | 0.78–0.85 | 0.89 | 0.37 | 0.29 | −0.005 | .55 |
| SSP, siblings ($n = 64$) | 0.87–0.90 | 0.81–0.88 | 0.36 | 0.30 | −0.007 | .60 |
| ECHO, siblings ($n = 26$) | 0.67–0.81 | 0.87 | 0.36 | 0.27 | 0.019 | .40 |

Sleep and RAR features were z-scored within each group and clustered separately using $k$-means ($k = 2$). Jaccard values quantify the stability of each cluster under bootstrap resampling (range across the two clusters; larger values indicate greater stability). Silhouette coefficients quantify within-cluster cohesion relative to between-cluster separation. The adjusted Rand index (ARI) quantifies agreement between sleep-derived and RAR-derived classifications, with values close to zero indicating little agreement beyond chance; permutation $p$ values are the proportion of permuted classifications with an ARI at least as large as observed. Sibling stability values were computed with 200 bootstrap resamples using a cluster-wise Jaccard procedure; applied to the affected groups, this procedure gave values within 0.05 of those shown.

Table S7: Comparisons of sleep and RAR measures between CYP with autism and siblings in SSP with adjustment for ADHD. $\beta$: standardised group coefficient (autism minus sibling) from linear mixed models with age as a covariate and a random intercept for family.

| | Adding ADHD diagnosis | | | Adding CBCL ADHD T-score | | | Excluding siblings with ADHD | | |
|---|---|---|---|---|---|---|---|---|---|
| Measure | $\beta$ | $p$ | $q$ | $\beta$ | $p$ | $q$ | $\beta$ | $p$ | $q$ |
| SPT (min) | 0.18 | .226 | .543 | 0.11 | .477 | .818 | −0.05 | .790 | .862 |
| TST (min) | 0.08 | .596 | .796 | 0.02 | .923 | .923 | −0.23 | .189 | .379 |
| WASO (min) | 0.16 | .281 | .562 | 0.14 | .383 | .783 | 0.29 | .107 | .257 |
| AI | 0.22 | .097 | .543 | 0.17 | .207 | .783 | 0.49 | .002 | .021 |
| SME (%) | −0.20 | .166 | .543 | −0.19 | .213 | .783 | −0.42 | .015 | .060 |
| IS | 0.17 | .145 | .543 | 0.11 | .392 | .783 | 0.08 | .573 | .862 |
| IV | −0.06 | .678 | .814 | 0.04 | .760 | .923 | 0.08 | .626 | .862 |
| M10 | 0.07 | .597 | .796 | −0.02 | .888 | .923 | 0.07 | .703 | .862 |
| L5 | 0.19 | .199 | .543 | 0.19 | .219 | .783 | 0.47 | .010 | .060 |
| RA | −0.10 | .470 | .796 | −0.13 | .376 | .783 | −0.37 | .020 | .060 |
| M10 midpoint (min) | −0.04 | .790 | .861 | 0.06 | .719 | .923 | 0.01 | .957 | .957 |
| L5 midpoint (min) | −0.01 | .931 | .931 | −0.03 | .790 | .923 | 0.05 | .765 | .862 |

Post hoc analyses. ADHD diagnosis: parent-reported. Parent-reported ADHD was present in 42 of 74 CYP with autism (56.8%) and 22 of 64 siblings (34.4%). The rightmost model excluded the 22 siblings with ADHD ($n = 116$). $q$: Benjamini–Hochberg FDR across the 12 measures within each model.

Table S8: Hierarchical regression models in SSP siblings ($n = 64$), using the same outcome, sleep and RAR pairings as in CYP with autism. Base models included the sleep measure; full models added the RAR measure.

| Outcome | Predictor | $\Delta AdjR^2$ [95% CI] | $\beta_{\mathrm{RAR}}$ [95% CI] | Std. $\beta$ | $q$ |
|---|---|---|---|---|---|
| ABC Social Withdrawal | TST + M10 | −0.013 [−0.015, 0.079] | −0.011 [−0.095, 0.076] | −0.04 | .937 |
| ABC Stereotypic Behaviour | WASO + L5 mid | −0.015 [−0.016, 0.018] | −0.0001 [−0.002, 0.005] | −0.01 | .937 |
| ABC Irritability | SPT + IS | −0.014 [−0.016, 0.050] | 2.175 [−6.14, 11.79] | 0.06 | .937 |
| SRS Total Score | SME + M10 | −0.016 [−0.017, 0.083] | 0.012 [−0.135, 0.157] | 0.02 | .937 |
| ABC Hyperactivity/Non-Comp. | SME + IS | −0.016 [−0.016, 0.045] | −0.884 [−12.35, 9.70] | −0.02 | .937 |
| CBCL Total Problems | WASO + IS | −0.017 [−0.017, 0.073] | −0.978 [−24.16, 22.28] | −0.01 | .937 |

OLS with HC3 standard errors; 2,000-resample percentile bootstrap CIs. $q$: Benjamini–Hochberg FDR across the six models. Sibling scores were concentrated at the low end of each scale (e.g. ABC Social Withdrawal mean 2.8, range 0–19; SRS T-score mean 48.2).

Table S9: Exploratory hierarchical regression models in CYP with 22q11.2DS using CAPA symptom counts as outcomes. Base models included age and the sleep measure; full models added the RAR measure.

| Outcome | Sleep | RAR | $n$ | $\Delta AdjR^2$ [95% CI] | Std. $\beta$ | $p$ | $q$ |
|---|---|---|---|---|---|---|---|
| *Pairing of the corresponding SSP outcome* | | | | | | | |
| ADHD symptoms | SME | IS | 43 | −0.015 [−0.024, 0.146] | 0.10 | .667 | .928 |
| ODD symptoms | SPT | IS | 43 | −0.015 [−0.024, 0.113] | 0.10 | .633 | .928 |
| Total symptoms | WASO | IS | 43 | −0.023 [−0.025, 0.145] | −0.02 | .928 | .928 |
| *SCQ pairing* | | | | | | | |
| ADHD symptoms | SME | M10 | 43 | −0.015 [−0.024, 0.132] | 0.13 | .614 | .819 |
| ODD symptoms | SME | M10 | 43 | 0.015 [−0.022, 0.202] | 0.29 | .244 | .819 |
| Anxiety symptoms | SME | M10 | 43 | −0.008 [−0.025, 0.157] | −0.20 | .443 | .819 |
| Total symptoms | SME | M10 | 43 | −0.022 [−0.025, 0.109] | −0.06 | .823 | .823 |

Outcomes were CAPA symptom counts, modelled as $\log(Y + 1)$. Total symptoms = sum of ADHD, ODD, anxiety, mood and OCD symptom counts. SSP counterparts: ADHD symptoms, ABC Hyperactivity/Non-compliance; ODD symptoms, ABC Irritability; total symptoms, CBCL Total Problems. OLS with HC3 standard errors; 2,000-resample percentile bootstrap CIs. $q$: Benjamini–Hochberg FDR within each block.

*Abbreviations used in the Supplementary Material:* ABC = Aberrant Behavior Checklist; AI = awakenings per sleep hour; ADHD = attention-deficit/hyperactivity disorder; ARI = adjusted Rand index; CAPA = Child and Adolescent Psychiatric Assessment; CBCL = Child Behavior Checklist; CYP = children and young people; IS = interdaily stability; IV = intradaily variability; L5 = mean activity during the least active 5-hour period; M10 = mean activity during the most active 10-hour period; ODD = oppositional defiant disorder; RA = relative amplitude; RAR = rest-activity rhythm; SCQ = Social Communication Questionnaire; SME = sleep maintenance efficiency; SPT = sleep period time; SRS = Social Responsiveness Scale; SSP = Simons Sleep Project; TST = total sleep time; WASO = wake after sleep onset.
